# Developing and validating predictive models for emergency department mortality in critically ill patients

**DOI:** 10.64898/2026.11.26.26369107

**Authors:** Kripa Maharjan, Aayush Chaulagain, Mala Deep Upadhaya, Maneesh Tripathi, Shruti Silwal, Bharat Kumar Bhattarai, Rony Maharjan, Saugat Bhandari, Aayush Rizal, Rusy Shrestha, Ashis Shrestha

## Abstract

Early mortality risk stratification of critically ill patients in the emergency department is difficult, particularly where data are incomplete and resources are limited. We developed and internally validated machine learning models for mortality using routinely collected data from a tertiary hospital in Nepal. We conducted a retrospective cohort study of 597 critically ill adults presenting to the emergency department of Patan Hospital between 2005 and 2024. Death in the emergency department or in hospital was modelled as a binary outcome. Predictors were selected using an ensemble of importance rankings from random forest, XGBoost and histogram-based gradient boosting models with 5-fold stratified cross-validation. Logistic regression, histogram-based gradient boosting and random forest models were compared. The final model was evaluated on a held-out test set (20%, n = 120) and compared with a modified National Early Warning Score 2 (NEWS2). Natural language processing and synthetic data augmentation were also explored. Five predictors were selected: arterial lactate, creatinine, urea, platelet count and resuscitation received. The cross-validated area under the receiver operating characteristic curve (ROC-AUC) was 0.654 for logistic regression, 0.694 for histogram-based gradient boosting and 0.707 (SD 0.054) for random forest. On the test set, at a threshold of 0.612, the random forest had recall 0.80 (95% CI 0.71–0.87), precision 0.77 (0.67–0.84) and F1-score 0.78 (0.71–0.85), but specificity was 0.38 (0.24–0.55). Test-set ROC-AUC was 0.666 for the random forest and 0.627 for the NEWS2-derived score. Natural language processing gave descriptive insight without adding predictive value, and synthetic data augmentation reduced the ROC-AUC (0.707 to 0.523). A five-variable random forest using routinely available data identified most patients who died, but discrimination was modest, specificity was low, and the evidence comes from one centre with internal validation only. Prospective and external validation are needed before any clinical use.

**Author summary:** Predicting which critically ill patients arriving at an emergency department are most likely to die is difficult, especially in busy hospitals with limited resources where clinical information is often incomplete. We studied 597 critically ill patients treated at the emergency department of Patan Hospital in Nepal and tested whether machine learning could use routine clinical data to identify patients at highest risk of death. Five pieces of information (blood lactate, creatinine, urea, platelet count and whether the patient received resuscitation) were enough to build a model that found about four in five of the patients who died. Its ability to separate patients who died from those who survived was modest, though slightly better than a manual early warning score, and it wrongly flagged many survivors. Analysing the text of clinical notes added little, and creating artificial patient records to enlarge the dataset made the model worse. These findings come from one hospital and were tested only on a portion of the same data. Before such a tool could be used in practice, it would need to be tested prospectively, in other hospitals, and built carefully into clinical workflows so that it supports rather than replaces clinical judgment.

## Introduction

The emergency department (ED) is the main entry point for critically ill patients who need rapid assessment and treatment [1–3]. Mortality in this group is high, yet early and accurate risk stratification remains difficult because presentations are heterogeneous, records are often incomplete, and decisions are time-critical [3,4]. Established tools such as the National Early Warning Score 2 (NEWS2) and intensive care unit (ICU) severity scores show only moderate performance in ED populations, largely because they rely on a limited set of variables and assume simple relationships between them [4–6].

Machine learning (ML) can capture non-linear relationships and interactions among clinical variables, and models based on random forests, gradient boosting and neural networks have reported high accuracy for mortality prediction [7–11]. However, many of these models were built on ICU data or highly curated datasets, which limits their relevance to real-world EDs where data are missing and workflows are constrained [12,13]. Evidence from low-resource settings, where records may be only partly digitised, is scarce.

Two further approaches are of interest in such settings. Natural language processing (NLP) may extract information from unstructured clinical text [14,15], and synthetic data augmentation may help when samples are small [16,17]. Their usefulness in partly digitised, low-resource data is uncertain.

This study aimed to develop and internally validate an interpretable mortality prediction model for critically ill ED patients using routinely available clinical data. Specifically, we aimed to identify key predictors using ensemble feature selection, compare multiple ML algorithms under real-world data conditions, compare the final model with a NEWS2-derived score, and evaluate the contribution of NLP-derived features and synthetic data augmentation. The model is intended as a decision-support aid for ED clinicians to flag patients at high risk of death for closer monitoring and earlier escalation of care; it is not intended to replace clinical judgment. Health inequalities between sociodemographic groups were not examined in this study (see Limitations). The study is reported according to the TRIPOD+AI statement [18] (S1 File) and the STROBE guideline for cohort studies (S2 File).

## Methods

### Ethics statement

The study was approved by the Institutional Review Committee of Patan Academy of Health Sciences on 21 March 2025 (approval number drs2503211995.A1). The committee waived the requirement for informed consent because the study used retrospective, de-identified records. The study was conducted in accordance with the Declaration of Helsinki. Patient records dated 2005 to 2024 were accessed through the Records Section of Patan Hospital between April 2025 and September 2025. The study team had access to identifying information while extracting data from the records. During data entry, all identifying information was removed and each patient was assigned a unique study number, so the analysis dataset contained no identifiers.

### Study design, setting and participants

This was a retrospective cohort study of critically ill adults who presented to the ED of Patan Hospital, a tertiary teaching hospital in Lalitpur, Nepal, between 2005 and 2024. The hospital is in transition to an electronic medical record and still relies largely on paper-based records. Between April 2025 and September 2025, all records the study team could access for patients who presented to the ED, including those subsequently admitted to the intensive care unit, were screened for eligibility. Adults aged 18 years or older were included if they were critically ill, defined as a life-threatening condition characterised by a high risk of imminent death, significant organ dysfunction, a need for intensive monitoring or intervention, and potential reversibility with timely care [19]. Of 1,529 accessible records, 356 were excluded because the patient was transferred to another hospital and 576 because the patient was not critically ill, leaving 597 patients for analysis. No records were excluded for incomplete data, and records with missing values were retained. Data were extracted from electronic and paper-based records by the study team and de-identified at the point of data entry.

Development and evaluation data were an internal 80:20 split of this single-centre cohort; there were no differences in setting, eligibility, outcome definition or predictors between them.

### Outcome

The outcome was all-cause mortality, combining death in the ED, death within 7 days and in-hospital death after 7 days into a single binary variable (death versus survival). Patients who left against medical advice (LAMA) were classified as survivors. Mortality was taken from the hospital record, so no subjective interpretation by outcome assessors was required. Outcome and predictor data were extracted from the same record by the same study team, so outcome assessment was not blinded to predictor values; because mortality is an objective, record-based outcome, this is unlikely to have influenced it. To prevent leakage, the diagnosis recorded at discharge or death, which reflects the outcome, was excluded from the predictors.

### Predictors

Candidate predictors comprised demographics (age, sex), vital signs, laboratory values (including arterial blood gas results), comorbidities, chief complaint, and interventions (intubation, cardiopulmonary resuscitation, fluid resuscitation, vasopressors). Predictors were taken from values recorded at ED presentation. Arterial lactate (mmol/L), creatinine (mg/dL; 1 mg/dL = 88.4 µmol/L), urea (mg/dL; 1 mg/dL = 0.166 mmol/L) and platelet count were used as continuous variables. Resuscitation received was a categorical variable recording the active resuscitative interventions given in the ED (fluids, vasopressors, invasive or non-invasive ventilation, cardiopulmonary resuscitation, alone or in combination). It is a treatment variable and was included deliberately as a proxy for clinician-recognised severity at the point of care. The diagnosis recorded at discharge or death was excluded from modelling because it would not be available at the time of prediction and would cause data leakage. Predictors were recorded by the treating team in routine care, and no further assessment was required.

### Sample size

The study size was planned using the rule of at least 10 outcome events per candidate predictor [20]. With about 50 candidate predictors, this implied at least 500 outcome events. We set a target of approximately 1,000 patients, because a larger sample is preferable and the expected mortality was high. Only 1,529 records were accessible, of which 597 patients were eligible, so the target was not reached. The 427 deaths correspond to about 8.5 events per candidate predictor, slightly below the planned ratio, although the final model has five predictors (about 85 events per predictor). This is acknowledged as a limitation. Sample size considerations for ML validation are discussed elsewhere [21].

### Data preparation and missing data

Variables were standardised and exploratory analysis was used to identify implausible values (for example, a recorded diastolic pressure near 1,000 mmHg) that most likely reflect data entry errors. These values were retained. Missing values were not removed. Only 27 of 597 records (4.5%) had complete information on all five final predictors, so a complete-case analysis was not feasible. For logistic regression, numeric predictors were imputed with the median and the categorical predictor with the most frequent value, followed by standardisation of the numeric predictors; the histogram-based gradient boosting (HGB) model handled missing values natively without imputation or scaling; and in the final random forest (RF) pipeline numeric predictors were imputed with the median and the categorical predictor with the most frequent value, with one-hot encoding of the categorical predictor. As an exploratory sensitivity analysis, missing values were also imputed using iterative imputation by chained equations (MICE), in which each predictor with missing values was predicted in turn from the other predictors using an XGBoost regressor, repeated until the imputed values stabilised. A single imputed dataset was generated. Predictor selection and random forest modelling were then repeated on this dataset. Because this analysis was not pre-specified and selected a different set of predictors, it was not used for the final model.

### Exploratory and statistical analysis

Data were examined using a Distribution–Trend–Correlation framework. Glasgow Coma Scale scores were compared between survivors and non-survivors using a one-sided Mann–Whitney U test, with the alternative hypothesis that non-survivors had lower scores. Categorical associations were tested with the chi-square test. The shock index was calculated as heart rate divided by systolic blood pressure and dichotomised at 0.9. Logistic regression, including interaction terms, was used to assess the NEWS2-derived score, with sex and age group as potential modifiers. Apart from the Mann–Whitney U test, all tests were two-sided, and a p-value below 0.05 was considered significant.

### Predictor selection

Predictor selection used a multi-stage ensemble approach. First, the top 15 features were ranked using random forest importance, random forest permutation importance, XGBoost importance and HGB permutation importance. Second, a random forest trained on these 15 features was used to compute permutation importance. Third, HGB permutation importance with 5-fold stratified cross-validation, measured by the area under the receiver operating characteristic curve (ROC-AUC), was used to rank the remaining features. After excluding the discharge or death diagnosis to prevent leakage, the five highest-ranked clinically available features were retained. Feature selection was performed on the full dataset, including the patients later assigned to the test set, before the train–test split. The selected predictors may therefore be optimistically matched to this dataset, and test-set performance may be overestimated (see Limitations).

### Model development and evaluation

Four modelling strategies were evaluated on the five selected predictors: (1) logistic regression, with numeric predictors imputed with the median, the categorical predictor imputed with the most frequent value, and numeric predictors standardised; (2) HGB, which handled missing values natively without imputation or scaling; (3) complete-case logistic regression, which was not carried forward because only 27 of 597 records (4.5%) had complete data; and (4) RF. Each was assessed using 5-fold stratified cross-validation, with ROC-AUC as the primary measure. RF had the highest mean cross-validated ROC-AUC and was selected as the final model.

The dataset was then split 80:20, stratified by outcome, into a training set (n = 477) and a test set (n = 120). The final RF was trained on the training set within a preprocessing pipeline: the numeric predictors (lactate, creatinine, urea and platelet count) were imputed with the median, and the categorical predictor (resuscitation received) was imputed with the most frequent value and one-hot encoded. The final RF used 500 trees, balanced class weights and no limit on tree depth, with a fixed random seed (random_state = 42). No hyperparameter tuning was performed; all other settings were scikit-learn defaults (a minimum of two samples to split a node, a minimum of one sample per leaf, and the square root of the number of predictors considered at each split). Logistic regression used balanced class weights, and HGB used 200 iterations with a learning rate of 0.05; their other settings were also scikit-learn defaults. The trained model and its preprocessing pipeline were saved as a serialised (pickle) file.

The model outputs a predicted probability of death, which was converted into a high-risk or low-risk classification using a probability threshold. The threshold (0.612) was chosen from the precision–recall curve of the test-set predictions to give a target recall of about 0.80, prioritising sensitivity for patient safety. Because the threshold was selected on the same test set used to report performance, the recall, precision, specificity and F1-score at this threshold are likely to be optimistic and should be regarded as exploratory; the threshold has not been validated on independent data. Test-set performance was summarised by F1-score, precision, recall (sensitivity), specificity and the confusion matrix. ROC-AUC was reported from cross-validation and on the test set. Wilson 95% confidence intervals were calculated for recall, precision and specificity, and a 95% bootstrap interval (20,000 resamples of the test-set confusion matrix) for the F1-score. An approximate 95% confidence interval for the test-set ROC-AUC was calculated with the Hanley–McNeil method. Calibration was not assessed. Model fairness across sociodemographic subgroups was not evaluated (see Limitations).

### Comparison with NEWS2

A NEWS2-derived score was calculated for the same test patients (n = 120) from respiratory rate, oxygen saturation, temperature, systolic blood pressure, heart rate and level of consciousness, using standard NEWS2 thresholds [6]. Temperature was recorded in degrees Fahrenheit and converted to degrees Celsius before scoring. Consciousness was approximated by a Glasgow Coma Scale score below 15, because the Alert, Voice, Pain, Unresponsive (AVPU) scale was not recorded. Two points were added for active resuscitative interventions (invasive ventilation, fluid resuscitation or cardiopulmonary resuscitation), and the total score was capped at 20. Missing NEWS2 components were scored as 0. The score was therefore a modified NEWS2. Patients with a score of 7 or more, the standard NEWS2 high-risk band, were classified as high risk. F1-score, precision and recall were calculated at this cut-off, and ROC-AUC from the continuous score. No confidence interval for the NEWS2-derived ROC-AUC and no formal test of the difference in ROC-AUC between the RF and the NEWS2-derived score were calculated.

### Natural language processing

NLP was applied to the chief complaint and treatment fields. Text was cleaned and standardised, medication names were normalised and converted into a binary medication matrix, and medication co-occurrence was visualised with heatmaps and network graphs. Patients were clustered by treatment profile using principal component analysis and k-means. Chief complaints were analysed using word frequencies and latent Dirichlet allocation, and associations with mortality were tested using chi-square tests, Fisher’s exact tests and odds ratios. Full free-text digitisation was not available, so analysis was limited to the text elements that had been digitised.

### Synthetic data augmentation

To address the small sample size, the dataset was doubled with synthetic records, and the full pipeline was re-run with and without imputation. Results were compared with the non-augmented models.

### Protocol, registration and patient involvement

No study protocol was prepared before the analysis, and the study was not registered. Patients and the public were not involved in the design, conduct or reporting of this study.

### Software

All analyses were performed in Python (version 3.14.2). Data were handled with pandas and NumPy, and statistical tests were performed with SciPy and statsmodels. Model development, preprocessing, imputation, cross-validation and permutation importance used scikit-learn. XGBoost was used for feature importance during predictor selection and as the estimator for multiple imputation by chained equations (MICE). Figures were produced with Matplotlib and seaborn.

## Results

### Participants and data

A total of 597 critically ill adults were included, of whom 300 were male and 297 female. Using a stratified 80:20 split, 477 patients were assigned to the training set and 120 to the test set. Overall, 427 patients (71.5%) died (16 in the ED, 264 within 7 days and 147 in hospital after 7 days) and 170 (28.5%) were classified as survivors (120 alive and 50 who left against medical advice). The training set had 341 deaths and 136 survivors, and the test set had 86 deaths and 34 survivors. Chief complaints were most often dyspnoea, fever and pain. Baseline characteristics of the cohort are shown in S3 Table.

### Exploratory and univariable findings

Each 1-point increase in the NEWS2-derived score was associated with about 12% higher odds of death (odds ratio 1.12, 95% CI 1.02–1.24; p = 0.023), although explanatory power was low (pseudo R² 0.009). The association did not differ significantly by sex (interaction p = 0.064) or age group (likelihood-ratio p = 0.128). A high shock index (above 0.9) was associated with higher mortality (82.5% versus 72.7%; chi-square p = 0.027). Glasgow Coma Scale scores did not differ significantly between survivors and non-survivors (Mann–Whitney U test, p = 0.057). Age group was not significantly associated with mortality among patients with a high shock index (p = 0.794).

### Predictor selection

Ensemble feature selection ranked the discharge or death diagnosis first, followed by lactate, creatinine, platelet count, urea and resuscitation received. After the diagnosis was excluded to prevent leakage, the five predictors retained were arterial lactate, creatinine, urea, platelet count and resuscitation received (Fig 1). These reflect tissue hypoperfusion, renal dysfunction, haematological derangement and clinician-recognised severity. The 5-feature set had a cross-validated ROC-AUC of 0.675 (SD 0.057) in the HGB selection framework.

**Fig 1.**
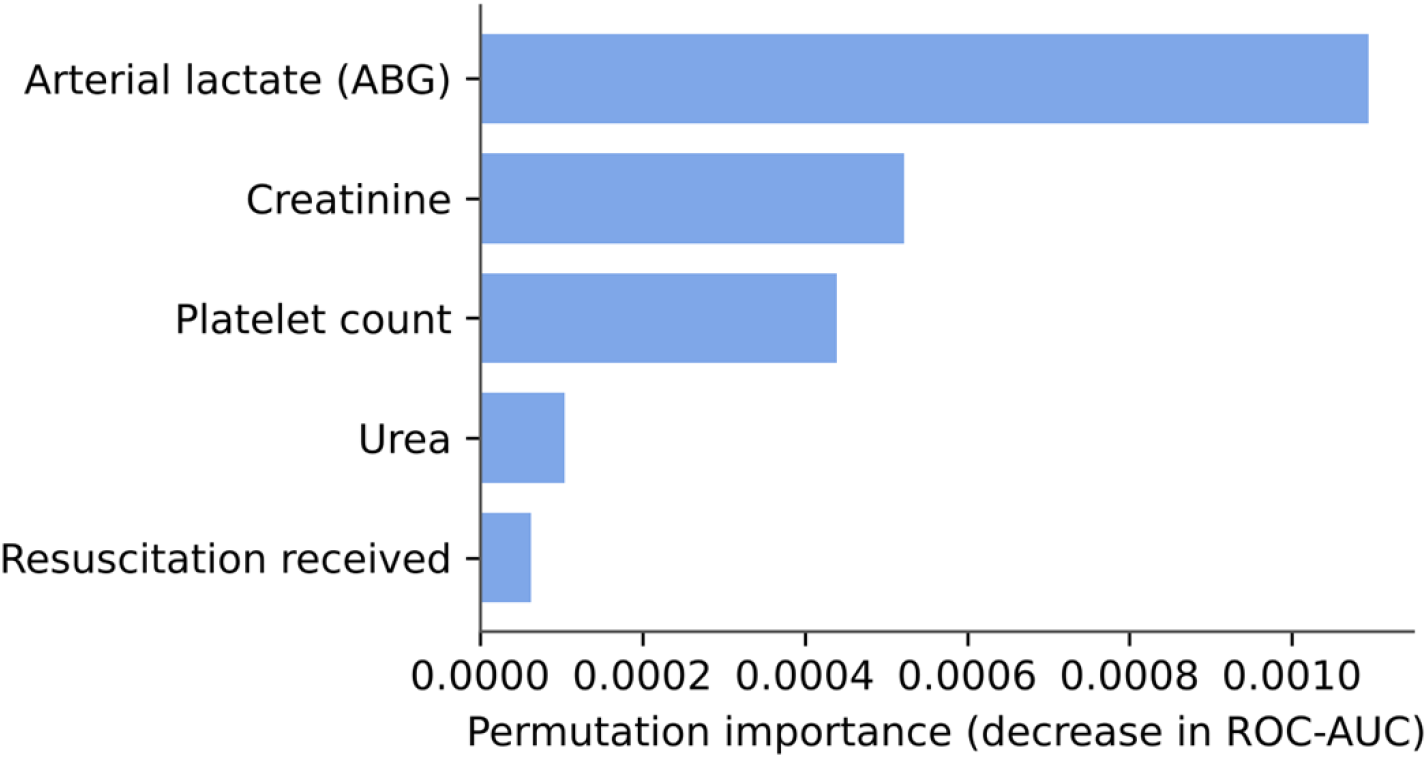
Permutation importance of the five selected predictors. Importance is the mean decrease in ROC-AUC (10 repeats) when each predictor is permuted, in a histogram-based gradient boosting model fitted to the top-15 feature set in the full dataset.

### Model comparison

Logistic regression with imputation and scaling had a mean cross-validated ROC-AUC of 0.654 (SD 0.031). HGB, which handled missing values natively, reached 0.694 (SD 0.063). Complete-case logistic regression could not be evaluated reliably because only 27 of 597 records (4.5%) were complete. RF reached the highest ROC-AUC, 0.707 (SD 0.054), and was selected as the final model (Table 1).

**Table 1.** Cross-validated performance of the candidate models (5-fold stratified cross-validation, five predictors).

| **Model** | **Algorithm and preprocessing** | **Mean ROC-AUC** | **SD** |
|---|---|---|---|
| 1 | Logistic regression; imputation and scaling | 0.654 | 0.031 |
| 2 | Histogram-based gradient boosting; native handling of missing values | 0.694 | 0.063 |
| 3 | Logistic regression; complete cases only | Not evaluated (4.5% of records complete) | — |
| 4 | Random forest (final model) | 0.707 | 0.054 |

### Final model performance

At the threshold of 0.612, the RF correctly identified 69 of the 86 deaths in the test set (17 missed) and correctly classified 13 of the 34 survivors (21 false alarms) (Figs 2 and 3). Recall was 0.80 (95% CI 0.71–0.87), precision 0.77 (95% CI 0.67–0.84), F1-score 0.78 (95% CI 0.71–0.85) and specificity 0.38 (95% CI 0.24–0.55). The test-set ROC-AUC was 0.67 (approximate 95% CI 0.56–0.77, Hanley–McNeil method), so the lower limit is close to chance discrimination. Because deaths made up about 72% of the test set, a rule that flagged every patient would reach a precision of 0.72 with a recall of 1.0, so the model’s precision is only modestly above this baseline.

**Fig 2.**
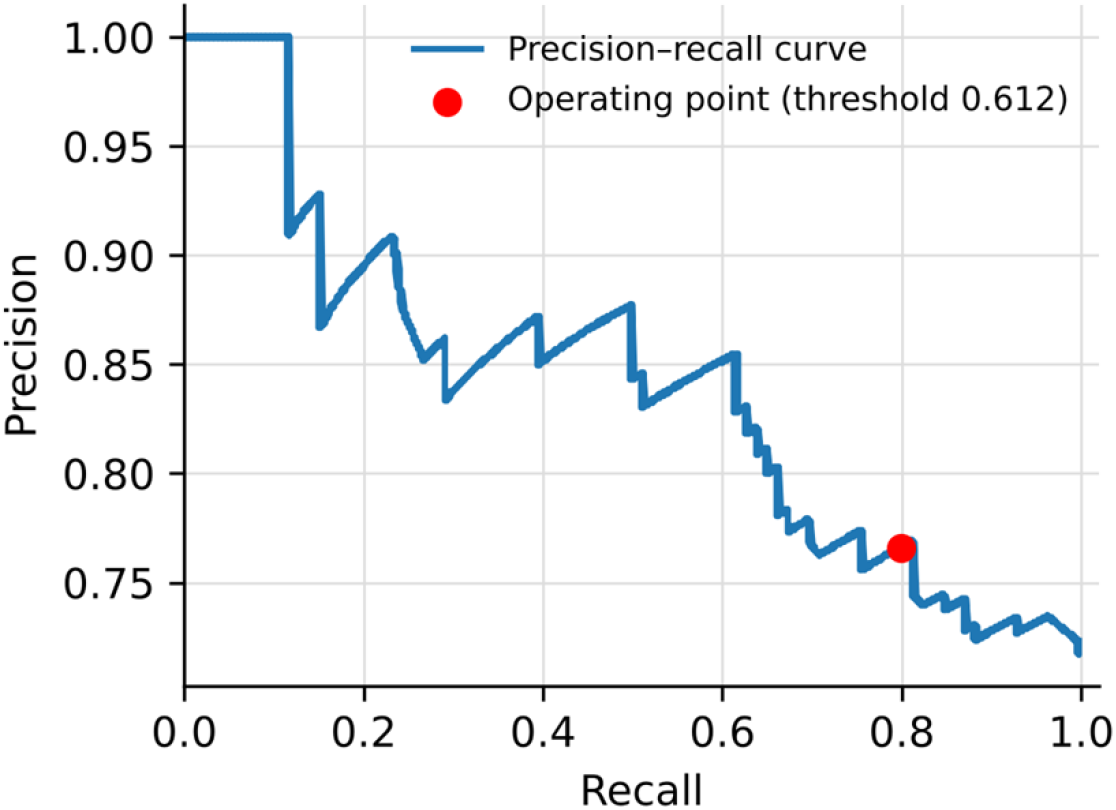
Precision–recall curve of the random forest on the test set. The red marker shows the operating point (threshold 0.612, recall about 0.80, precision about 0.77).

**Fig 3.**
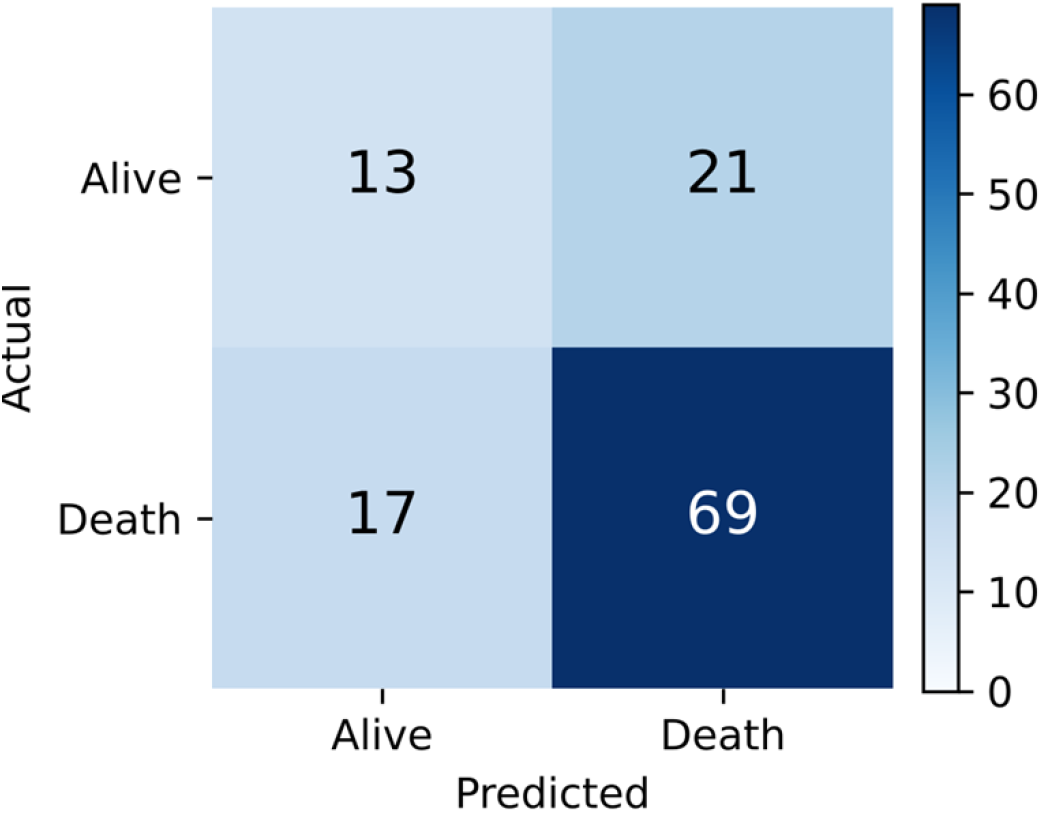
**Confusion matrix of the random forest on the test set at a threshold of 0.612.**

### Comparison with the NEWS2-derived score

On the same test patients, the RF had a ROC-AUC of 0.666 compared with 0.627 for the NEWS2-derived score. The NEWS2-derived score had a similar F1-score (0.785 versus 0.784), slightly lower precision (0.747 versus 0.767) and slightly higher recall (0.826 versus 0.802) (Table 2). No confidence interval for the NEWS2-derived ROC-AUC and no formal test of the difference in ROC-AUC were calculated.

**Table 2.** Test-set performance (n = 120) of the random forest at threshold 0.612 and the NEWS2-derived score.

| **Measure** | **Random forest** | **95% CI (random forest)** | **NEWS2-derived score** |
|---|---|---|---|
| ROC-AUC | 0.666 | 0.56–0.77 (approximate, Hanley–McNeil) | 0.627 |
| F1-score | 0.784 | 0.712–0.847 (bootstrap) | 0.785 |
| Precision | 0.767 | 0.669–0.842 | 0.747 |
| Recall (sensitivity) | 0.802 | 0.706–0.873 | 0.826 |
| Specificity | 0.382 | 0.239–0.550 | Not reported |

### Imputation strategy and synthetic data augmentation

In an exploratory comparison, MICE imputation with an XGBoost estimator gave a cross-validated ROC-AUC of 0.740 (SD 0.042) with RF, but it selected a different set of predictors (creatinine, neutrophils, intubation, lactate and C-reactive protein), so it is not directly comparable with the five-predictor model. Synthetic data augmentation consistently degraded performance: ROC-AUC fell from 0.707 to 0.523 without imputation and from 0.740 to 0.496 with imputation, false positives increased (48 versus 19 with imputation), and the selected predictors shifted to less clinically relevant variables (Table 3).

**Table 3.** Effect of imputation and synthetic data augmentation on random forest performance.

| **Strategy** | **CV ROC-AUC (SD)** | **Threshold** | **TP** | **FN** | **TN** | **FP** | **F1** | **Recall** |
|---|---|---|---|---|---|---|---|---|
| No imputation | 0.707 (0.054) | 0.612 | 69 | 17 | 13 | 21 | 0.784 | 0.802 |
| No imputation + augmentation | 0.523 (0.035) | 0.626 | 140 | 29 | 19 | 51 | 0.778 | 0.828 |
| MICE + XGBoost imputation | 0.740 (0.042) | 0.638 | 74 | 12 | 15 | 19 | 0.827 | 0.860 |
| MICE imputation + augmentation | 0.496 (0.035) | 0.672 | 160 | 24 | 7 | 48 | 0.816 | 0.870 |

TP, true positives; FN, false negatives; TN, true negatives; FP, false positives. In the augmented analyses the dataset was doubled in size, so counts are not comparable with the non-augmented rows.

### Natural language processing

Ceftriaxone, pantoprazole and furosemide were the most commonly used medications, and ceftriaxone was central to most co-prescriptions. Emergency resuscitative drugs (epinephrine, atropine, calcium) were concentrated among patients who died in the ED, whereas supportive care (intravenous fluids, furosemide, pantoprazole, paracetamol) was more common among survivors. These patterns reflect illness severity and local practice rather than independent predictive signals. Chief complaint categories were not associated with mortality (overall chi-square p = 0.94); dyspnoea, for example, had an odds ratio of 1.03 (p = 0.92), and Fisher’s exact tests of individual complaints were also non-significant. NLP-derived features therefore provided contextual insight but no incremental predictive value. Chief complaint was considered as a candidate predictor during feature selection but was not retained, so NLP-derived information provided descriptive context but was not incorporated into the prediction model.

## Discussion

### Principal findings

In this single-centre cohort of critically ill ED patients, a random forest using five routinely available variables identified about four in five of the patients who died, using a threshold chosen to prioritise sensitivity. However, discrimination was modest (cross-validated ROC-AUC 0.707; test-set ROC-AUC 0.666), specificity was low (0.38), and the gain over a NEWS2-derived score was small. These results support the feasibility of simple, interpretable ML-based risk stratification from routine data, but not its readiness for clinical use.

### Predictors

The selected predictors reflect core pathophysiology encountered in emergency care: lactate as a marker of shock and hypoperfusion, creatinine and urea as markers of renal dysfunction and systemic illness, platelet count as a marker of inflammatory or consumptive processes, and resuscitation received as a proxy for clinician-recognised severity. This agrees with prior work showing that physiological derangement and acute severity, rather than demographics alone, drive mortality among critically ill ED patients [3,4,22–26]. Resuscitation received is a treatment variable that partly reflects clinician judgment, so its contribution may not generalise to settings with different practices, and the model should be read as flagging patients already recognised as sick as well as those at risk.

### Comparison with other studies

Published ML models for ED mortality report improved discrimination over traditional scores by integrating laboratory results, comorbidities and treatment variables, with some triage-based models reaching very high ROC-AUCs [7–9]. Our discrimination was lower than these reports. Several explanations are plausible, including the small sample, extensive missingness, a long study period, and the restriction to five predictors available in a low-resource setting. Systematic reviews also caution that reported performance is often optimistic, with substantial heterogeneity, risk of bias and limited external validation [7,27]. Published random forest models report ROC-AUCs from 0.74 upwards, with recall of 0.80–0.96 in trauma, stroke and critical care cohorts [28–30], and random forest models built on routine variables have been reported to outperform NEWS alone [31]. Our findings are consistent with that direction but show a much smaller margin.

### Threshold, false alarms and clinical use

We chose a threshold to reach recall of about 0.80 because missing a deteriorating patient is generally more harmful than over-triaging a survivor. The cost of that choice was low specificity: 21 of 34 survivors were flagged. In a setting where about 72% of patients die, as in this cohort, a model flagging almost everyone gives little additional information, and alert thresholds that are too sensitive can contribute to alarm fatigue [32]. The model might be most useful as an aid to prioritise patients for closer monitoring alongside standard assessment, not as a stand-alone triage tool. Intended users would be ED clinicians. Any lactate measurement was available for only 51 of 597 patients (8.5%), and arterial blood gas lactate for 32 (5.4%), so the model needs imputed inputs in practice; where key inputs are missing, clinicians should default to NEWS2 and clinical assessment. Use of the model requires no interaction beyond entering the five values, but users should understand that it was built and tested on a single centre. Evidence that such tools change outcomes, length of stay or crowding is lacking, and prospective implementation studies are needed [27,33].

### Comparison with NEWS2

The RF had a higher ROC-AUC than the NEWS2-derived score (0.666 versus 0.627), but F1-score and recall were similar or slightly lower. No confidence interval was calculated for the difference in ROC-AUC and no formal test was done, so we cannot say that the difference is statistically significant. The comparator was a modified NEWS2 with a conscious-level proxy and an added resuscitation component, applied to a small test set of 120 patients. We therefore regard the difference as suggestive, not conclusive. Random forest models can accommodate missing inputs more flexibly than scores that need every parameter [12]. They have also been reported to remain stable in relatively small datasets [34].

### Imputation and missing data

Missing data were extensive: only 4.5% of records were complete for the five predictors. The exploratory MICE-based analysis gave higher cross-validated ROC-AUC (0.740) but chose different predictors, so it should be re-examined in a pre-specified analysis. Careful imputation preserves clinically coherent relationships between variables, whereas the naive synthetic augmentation we tested did not.

### Natural language processing

NLP extracts potentially useful clinical information from unstructured text [15,35–37], and medication data have been shown to improve mortality prediction in other settings [38]. In our data, NLP was applied to digitised chief complaints and treatments only, because handwritten notes were not digitised. Medication patterns mostly reflected severity and institutional workflows (for example, ceftriaxone and pantoprazole use), and complaint categories were not associated with mortality. With fuller digitisation of clinical notes, the predictive value of text may increase, but this remains untested here.

### Synthetic data augmentation

Oversampling and synthetic generation can help with small samples and rare events, but they may produce implausible records and distort distributions in small clinical datasets [16,17]. Our simple doubling of the dataset reduced ROC-AUC to about 0.5 and increased false positives, in line with that concern. More advanced generative approaches, such as conditional GANs, may produce more realistic data [39–42], but they need rigorous validation, subgroup analysis and assessment of distributional similarity before use.

### Implementation and ethical considerations

Adoption of AI decision support in the ED depends on transparency, workflow fit, training, governance and equity as well as accuracy. Interpretable models with few inputs may be easier to trust than complex “black box” models [43]. Ethical issues include data privacy, algorithmic bias, accountability for AI-supported decisions, and unequal access to computing infrastructure between tertiary and smaller hospitals [27,33].

## Limitations

This study has several limitations. It was a single-centre retrospective study over a long period (2005–2024), during which clinical practice and documentation may have changed, and its findings may not generalise. The sample (597 patients) was smaller than the planned target of about 1,000, and the 120-patient test set gives wide confidence intervals. Missing data were extensive and partly informative, and patients who left against medical advice (n = 50) were classified as survivors although their outcomes after leaving are unknown, which could underestimate mortality. Only the records accessible to the study team were screened, from a largely paper-based archive, so the cohort may not represent all critically ill ED patients seen between 2005 and 2024, and selection bias is possible. The outcome combined deaths at different times. The model includes a treatment variable (resuscitation received). Evaluation was internal only: feature selection used the whole dataset before the train–test split and the classification threshold was chosen on the test set, both of which can make test performance optimistic. Calibration was not assessed. The NEWS2 comparator was a modified score derived from retrospective data, and scoring missing components as normal may have underestimated its performance. Fairness across sociodemographic subgroups (for example sex and age) was not evaluated, so differential performance cannot be excluded. Handwritten notes were not digitised, limiting the NLP analysis. No prospective or external validation was performed.

## Conclusion

A random forest model using five routinely available variables (arterial lactate, creatinine, urea, platelet count and resuscitation received) identified most patients who died in a single-centre cohort of critically ill ED patients, with modestly better discrimination than a NEWS2-derived score. However, specificity was low, and performance was estimated only by internal validation. The model could complement existing scores but should not be used clinically until it has been validated prospectively and externally, and evaluated for fairness and for its effect on clinical decisions and outcomes.

## Declaration of generative AI and AI-assisted technologies in the manuscript preparation process

During the preparation of this work, the authors used ChatGPT to correct grammatical errors, PerplexityAI to conduct literature searches, and Claude (Anthropic) to assist with revising the manuscript and verifying the TRIPOD+AI and STROBE checklists. After using these tools, the authors reviewed and edited the content as needed and take full responsibility for the content of the published article.

## Data availability statement

The de-identified dataset underlying this study is available in Zenodo at https://doi.org/10.5281/zenodo.24213356 under the Creative Commons Attribution 4.0 International (CC BY 4.0) licence. The analysis code is available on GitHub at https://github.com/kripa35/ER-Mortality-Prediction under the MIT licence.

## Data Availability

https://doi.org/10.5281/zenodo.24213356

## Acknowledgments

We thank the Records Section and the IT staff of Patan Hospital for their support with data access.

## Supporting information

S1 File. TRIPOD+AI reporting checklist.

S2 File. STROBE checklist for cohort studies.

S3 Table. Baseline characteristics of the 597 patients.

## Notes

### Competing Interest Statement

The authors have declared no competing interest.

